# Objectively Measured Overnight Smartphone Use Among Adolescents: Who, What, When, and How?

**DOI:** 10.64898/2026.12.29.26371693

**Authors:** Xiaoran Sun, Celia T. Lee, Ting Xu, Kimberly Molaib, Nicholas Haber, Nilàm Ram, Byron Reeves, Thomas N. Robinson

**Author notes:** Address correspondence to: Xiaoran Sun, Ph.D., Department of Family Social Science, University of Minnesota, 290 McNeal Hall, 1985 Buford Ave., St. Paul, MN 55108.

## Abstract

**Purpose:** Concerns persist about overnight smartphone use (OSU) interfering with adolescents’ sleep. Objective, longitudinal data on adolescent OSU is limited. This study describes adolescents’ OSU patterns over time and tests their temporal, demographic, and behavioral correlates.

**Methods:** The sample included 141 adolescents aged 13–17 who provided a total of 8,237 nights of valid smartphone data. The study collected continuous smartphone data and fortnightly surveys for six months. Bayesian multilevel models tested associations of temporal factors, demographics, and self-reported smartphone and sleep behaviors with OSU likelihood and duration.

**Results:** Median [Interquartile Range] OSU duration was 38.75 [2.09–78.21] minutes/night (10PM–7AM), with 7.00 [2.00–11.50] use sessions, 10.50 [3.00–28.50] switches across apps, and 6.00 [2.62–9.00] unique apps used. Descriptives revealed between-person and within-person variabilities in OSU and idiosyncratic app use patterns. Adolescents with higher frequency of sleeping with the phone next to them had higher OSU likelihood (odds ratio, 2.26; 95% CI, [1.37–3.84]) and longer duration (exponentiated coefficient, 1.89; 95% CI, [1.45–2.45]). During periods with higher frequency of sleeping with the phone nearby and perceived phone addiction, they had longer OSU duration (1.05 [1.01–1.09]; 1.05 [1.01–1.09]). Frequency of being woken up by phone at night, bedtime, and sleep duration were also associated with OSU.

**Discussion:** Findings underscore the night-to-night and person-to-person variabilities of adolescent OSU. Adolescents’ sleeping with the phone next to them was the most consistent predictor of OSU, suggesting that physical separation from phone during sleep time should be prioritized in public health guidance.

**Implications and Contributions:** Smartphone use was characterized by a median duration of 40 minutes/night, with substantial within-person and between-person variability. Video-watching and social apps were used the most during highest use nights. Sleeping with the phone nearby consistently predicted adolescents’ overnight smartphone use. The findings inform public health guidance for protecting adolescents’ sleep.

---

Policymakers, parents, educators, health professionals, and many other stakeholders have expressed concerns about the high intensity of adolescents’ smartphone use interfering with sleep [1]. Given the central role of sleep in adolescent health across many domains, including brain function, physical and mental health, academic performance, and social relationships, understanding how adolescents use smartphones overnight is essential [2–6]. A detailed understanding of overnight smartphone use (OSU) requires examining not only duration and frequency but also which applications (apps) dominate nighttime engagement, how use patterns vary between adolescents and within each individual over time, and for which adolescents and under what circumstances adolescents use smartphones overnight.

Recently, studies have been using passive sensing tools to collect objective measures of adolescents’ smartphone use to avoid the inaccuracies, biases, and temporal crudeness of self-reports [7–10]. These studies have collectively linked OSU to shorter sleep duration, delayed bedtime and wake-up time, and lower sleep quality. Importantly, OSU–sleep associations are more salient when examining within-person variations than between-person differences [10–13]. For example, in a subsample of 791 adolescents from the Adolescent Brain Cognitive Development (ABCD) study whose smartphone application use was tracked using a passive sensing tool for up to 3 weeks, OSU duration was related to sleep outcomes at the within-person level, but not the between-person level [11]. Similarly, in a Dutch sample of 155 adolescents whose smartphone use was also tracked for up to 3 weeks with passive sensing, changes in post-bedtime smartphone use were associated with changes in sleep quality only within-person but not when comparing between persons [13]. These findings emphasize the importance of using such tools to objectively track adolescents’ smartphone use longitudinally and to examine within-person variation over time.

Moreover, data collected through passive sensing tools provide fine-grained measures of different app usage beyond total screen time, allowing tests of how the overnight use of different apps is associated with sleep outcomes. For example, the Dutch study mentioned above found that the post-bedtime time spent on gaming apps, but not on social media or video players, is associated with sleep quality [13]. Another study employing objective measures of youth smartphone use overnight also highlighted that gaming was a specific category that predicted less sleep time [14]. A recent study based on the ABCD sample focused on smartphone use on school nights revealed that social media apps were used the most overnight [15]. These findings highlight the importance of capturing specific app use in examining their specific implications for adolescent sleep. However, most prior studies focused on general app categories, limiting the understanding of which specific apps mostly detract from adolescents’ sleep.

Informed by existing research highlighting the important implications of OSU for adolescent sleep and the important role of sleep in adolescents’ health, the current study aims to provide a detailed, longitudinal understanding of adolescents’ objective OSU. Specifically, we used Screenomics, a passive sensing approach that captures continuous screen activities directly from participants’ smartphones, from adolescents aged 13–17 years for up to 6 months [16]. Tracking adolescents for 6 months moved beyond the shorter tracking time windows in prior research on OSU, allowing us to examine within-person variation to a greater extent. We also investigated the specific apps and app categories that adolescents use overnight and tested associations with OSU, including timing factors (day of study participation, weekend vs. weekday nights, summer vs. other seasons), demographic characteristics (age, gender, race and ethnicity, parent education), and between-person differences and within-person variations in individuals’ smartphone use habits (sleeping with the phone next to them, silencing/turning off/putting away the phone, being woken up by the phone, and perceived smartphone addiction) and sleep behaviors (i.e., bedtime and sleep duration) [15,17].

## Methods

### Participants and Procedure

This study used data from the Adolescent and Family Screenome Study, a part of the Human Screenome Project, a prospective, observational study of adolescents (aged 13–17) that assessed objective smartphone use and well-being for 6 months [18]. Participants were recruited between May 2021 and June 2022 across the U.S. via online advertisements. Advertisements directed interested adolescents to the study website to learn about the study and, if interested, complete an eligibility screening questionnaire. Participants were required to be 13–17 years old at enrollment, live in the U.S., and be the sole and regular user of a single Android smartphone. Potentially eligible adolescents and their parents/guardians were invited to schedule a videoconference with a researcher to verify eligibility, review the study procedure, and complete parental/guardian-signed consent and HIPAA authorization and adolescent-signed assent for participation.

Among 1,662 families with adolescents determined eligible based on the screening questionnaire, 1,165 scheduled a videoconference enrollment meeting with the researcher, 288 attended the meeting, and 152 families (including 163 adolescents) were enrolled in the study. Of those families not enrolled, 25 families encountered technical issues with the videoconference; 23 refused to turn on their camera or verify their identity; 40 parents/guardians or adolescents attended the meeting without an adolescent or a parent/guardian; adolescents from 8 families did not meet eligibility; and 40 did not consent to participate.

Once enrolled, each adolescent installed the Screenomics app on their smartphone and was asked to keep it running throughout participation. The app runs unobtrusively in the background, capturing screenshots every 5 seconds with event logs (e.g., screenshot captures, foreground apps) whenever the screen is on. The data were encrypted and uploaded to a secure research server. Adolescents were also contacted via text/emails every two weeks to complete online surveys (including measures on sleep habits and smartphone behaviors) through REDCap. The protocol was approved by the Stanford University Medical IRB.

Of 163 adolescents enrolled, 141 (67 female [47.5%]; mean [SD] age at baseline, 15.5 [1.4] years) had at least one night of smartphone data and were included in the analysis, providing a total of 8,237 nights (mean [SD] = 58.4 [44.5], range = 1–161 across participants) of valid data and 1,435 surveys (10.2 [3.8], 1–13). **Table 1** shows demographic characteristics of the final sample.

**Table 1.**
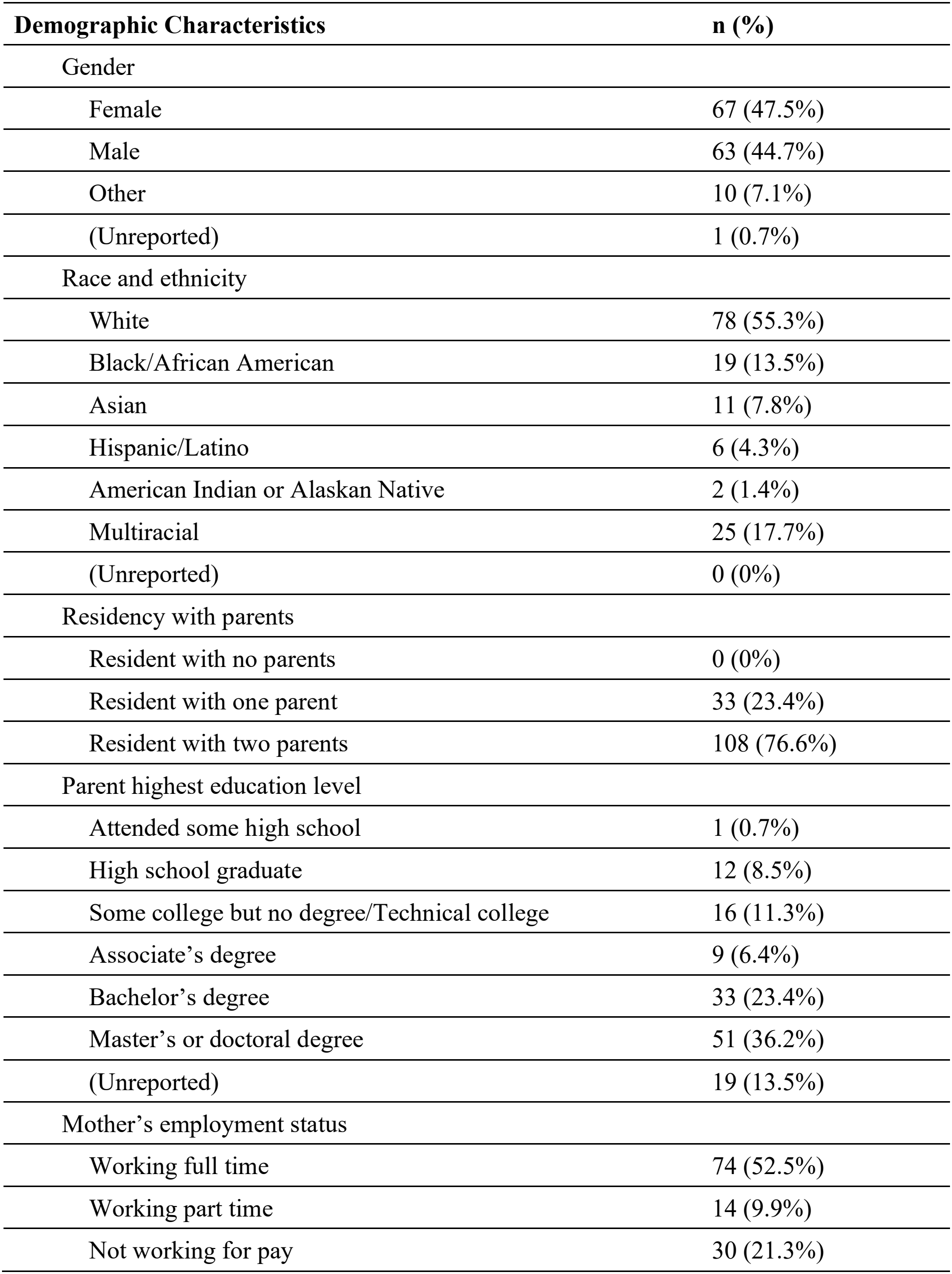
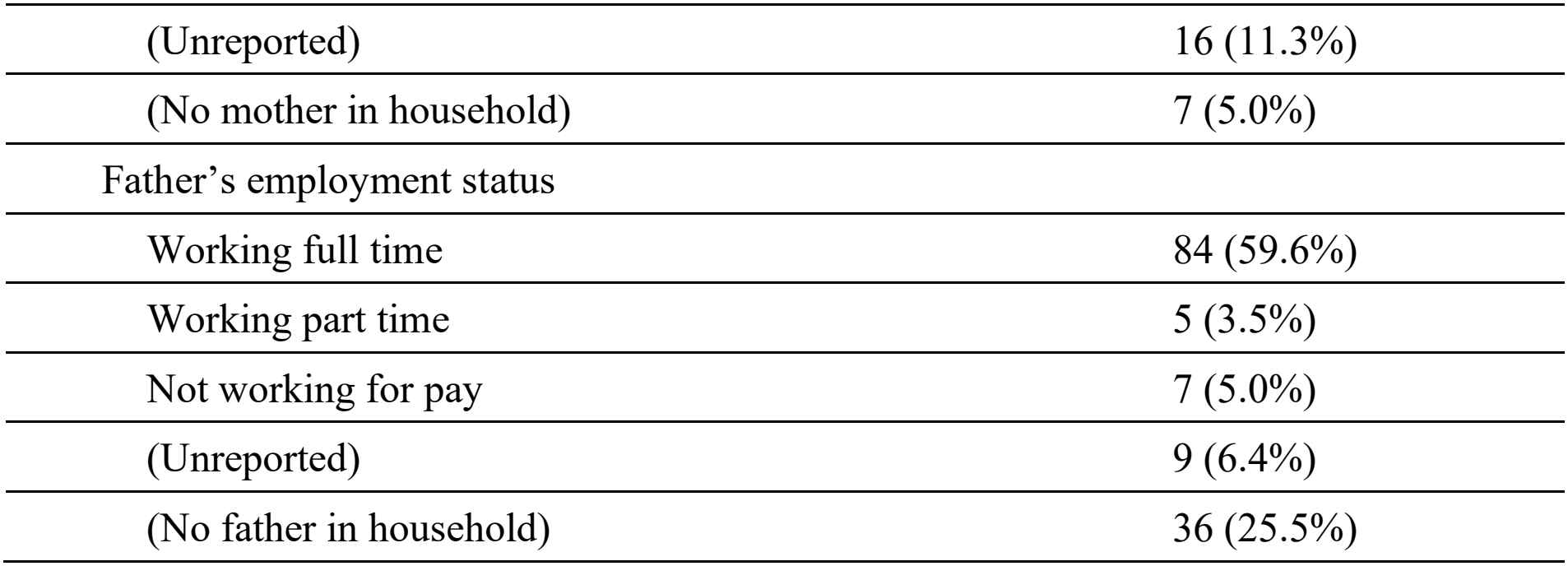
Demographic Characteristics of the Adolescent Participants at Baseline (N = 141)

## Measures

We used the event logs collected by the Screenomics app to measure participants’ OSU, including timing and duration of smartphone and app use. We operationalized the overnight period from 10PM to 7AM (across 9 hours), because (1) the median self-reported wake-up time was 7AM, and (2) 9 hours is the midpoint of the CDC’s recommended sleep duration of 8–10 hours for teens aged 13–17 [19]. This operationalization ensures independence between OSU and the self-reported bedtime and sleep duration, which were tested as predictors of OSU. However, we investigated OSU during the self-reported sleep period in supplemental analysis.

We computed four overall use metrics during the overnight period: *Use duration* as the total duration the smartphone screen was on, *number of sessions* based on periods from screen-on to screen-off, *frequency of app switches* as the number of times the foreground app switched overnight, and *number of unique app*s used during OSU. These metrics together capture how active and interactive adolescents were with smartphones overnight.

We also calculated *use duration* of each *app* and each *app category* overnight. App categories were defined based on a combination of Google Play Store app categorization and human labeling [8]. Example categories include “Social” (e.g., TikTok, Instagram), “Video Watching” (e.g., YouTube, Netflix), “Messaging” (e.g., WhatsApp, Messages), “Communication” (e.g., Phone Call, Gmail), and “Gaming” (e.g., CandyCrush, Clash Royale).

To reduce the likelihood of overestimating OSU before computing the metrics, we examined screenshots collected by the Screenomics app during continuous use sessions of system apps, screensavers, and clock apps, and excluded extended sessions consisting only of consecutive lock screens, home screens, or timers without any other app content (**Appendix A**).

For analysis of potential correlates of OSU, we captured (1) temporal factors—*day of study participation*, *weekend vs. weekday*, *season (summer vs. other seasons);* (2) participant demographics—*age*, *gender, race and ethnicity*, *parent education*; (3) smartphone behaviors that adolescents reported every two weeks, including *frequency of sleeping with the phone next to them*, *silencing/turning off/putting away the phone when going to sleep*, *being woken up by their phone at night*, and *perceived addiction to their smartphone;* (4) sleep behaviors reported every two weeks including school night and non-school night *bedtime* and *sleep duration* (**Appendix B**).

## Analysis

Given the skewness of the data distributions, we calculated OSU metrics based on the within-participant cross-night median for (a) all nights of participation and (b) nights where use duration was non-zero. We quantified the within-person variability for the OSU metrics with Intraclass Correlation (ICC).

We used multilevel modeling (MLM) to analyze associations with OSU duration, given the clustered nature of the data (nights within participants). We chose Bayesian estimation for MLM due to its capacity for computing standardized coefficients, greater estimation accuracy, and better accommodation to skewness compared to traditional MLM methods [20,21]. Given that OSU duration followed a zero-inflated, long-tailed distribution, we compared hurdle lognormal and hurdle gamma models (more details in **Appendix C**). Models include two parts: (1) the zero part where logistic regression predicts the likelihood of non-zero vs. zero (i.e., whether the participant used their smartphone at all overnight); (2) the positive part where a continuous distribution model predicts the magnitude of the OSU duration conditional on being non-zero. All models were estimated using the ‘brms’ package in R. We used a simulation-validated, multi-step, single imputation approach to accommodate missing data (**Appendix D**) [18].

## Results

**Table 2** shows OSU metrics and self-reported smartphone and sleep behaviors. Overnight, from 10PM to 7AM, adolescents used their smartphones a median of 38.75 minutes per night, over 7 sessions, switching 10.50 times between 6 unique apps. Adolescents also used their smartphones—sometimes extensively—during the time that they reported after bedtime (**Table E1, Appendix E**). Further, **Figure E1** shows that OSU occurred throughout the entire night, though adolescents used smartphones more earlier than later in the night and tended to use smartphones first thing in the morning.

**Table 2.** Objective Overnight Smartphone Use Metrics (Nightly) From 10PM to 7AM for the Total Sample, Based on Cross-Night Median Within Each Participant Across All Nights and Across Nights Where the Smartphone was Used (i.e., Non-Zero Use Nights), and Cross-Night Intraclass Correlation Coefficients (ICC), and Self-Reported Smartphone Use Behaviors and Sleep.

| **Variable** | **Median (IQR)** | **Range** | **Mean (SD)** | **ICC**<sup>a</sup> |
|---|---|---|---|---|
| **Use duration (minutes)** |  |  |  |  |
| All nights | 38.75 (2.09—78.21) | 0—539.90<sup>b</sup> | 59.69 (83.60) | 0.58 |
| Non-zero use nights | 46.23 (13.26—94.47) | 0.07—540.00<sup>b</sup> | 70.66 (87.79) | - |
| **Number of sessions** |  |  |  |  |
| All nights | 7.00 (2.00—11.50) | 0—64.28 | 8.23 (8.64) | 0.41 |
| Non-zero use nights | 8.25 (4.00—13.00) | 0—76.07 | 10.24 (9.16) | - |
| **Frequency of app switches** |  |  |  |  |
| All nights | 10.50 (3.00—28.50) | 0—122.00 | 20.60 (23.25) | 0.48 |
| Non-zero use nights | 17.00 (7.11—31.82) | 0—142.00 | 25.12 (26.34) | - |
| **Number of unique apps** |  |  |  |  |
| All nights | 6.00 (2.62—9.00) | 0—17.50 | 6.23 (4.57) | 0.52 |
| Non-zero use nights | 6.71 (4.50—10.00) | 1.00—20.00 | 7.42 (4.14) | - |
| **Social apps duration (minutes)** |  |  |  |  |
| All nights | 1.00 (0—19.58) | 0—204.09 | 14.74 (26.96) | 0.39 |
| Non-zero use nights | 6.66 (0—24.07) | 0—244.99 | 18.71 (30.58) | - |
| **Video Watching apps duration (minutes)** |  |  |  |  |
| All nights | 0 (0—6.93) | 0—322.34 | 15.70 (45.82) | 0.53 |
| Non-zero use nights | 0 (0—6.93) | 0—322.34 | 15.70 (45.82) | - |
| **Communication apps duration (minutes)** |  |  |  |  |
| All nights | 0.04 (0—1.28) | 0—21.91 | 1.41 (3.39) | 0.15 |
| Non-zero use nights | 0.25 (0—1.67) | 0—28.44 | 1.94 (4.26) | - |
| **Messaging apps duration (minutes)** |  |  |  |  |
| All nights | 0 (0—0.92) | 0—68.30 | 1.81 (7.13) | 0.34 |
| Non-zero use nights | 0 (0—1.15) | 0—68.30 | 2.09 (7.54) | - |
| **Gaming apps duration (minutes)** |  |  |  |  |
| All nights | 0 (0—0) | 0—58.27 | 1.61 (6.94) | 0.26 |
| Non-zero use nights | 0 (0—0) | 0—58.27 | 2.04 (7.38) | - |
| **Self-Reported Smartphone Use Behaviors and Sleep**<sup>c</sup> |  |  |  |  |
| Frequency of sleeping with the phone next to you | 3.00 (1—4) | 0—4 | 2.37 (1.66) | 0.83 |
| Frequency of silencing/turning off/putting away the phone when going to sleep | 3.00 (1—4) | 0—4 | 2.56 (1.57) | 0.71 |
| Frequency of being woken up by phone at night | 0 (0—1) | 0—3 | 0.37 (0.64) | 0.51 |
| Perceived addiction to the smartphone | 0 (0—1) | 0—1 | 0.35 (0.47) | 0.79 |
| Bedtime | 11:00pm (10:00pm—12:18am) | 8:07pm—5:00am | 11:23pm (1 hour 50 minutes) | 0.58 |
| Wake-up time | 7:00am (6:15am—8:20am) | 5:00am—2:00pm | 7:31am (1hour 49 minutes) | 0.46 |
| Sleep duration (hours) | 8.46 (7.61—9.03) | 3.77—13.5 | 8.45 (1.62) | 0.44 |

Abbreviations: IQR, interquartile range; SD, standard deviation.
<sup>a</sup>ICC, intraclass correlation coefficient, indicating the proportion of variance attributable to stable between-person differences. Unlike other measures shown in the table, were calculated across all nights for objective smartphone use measures and across all every two-week surveys for self-reported measures, across all participants, instead of being computed based on the cross-night, within-participant median.
<sup>b</sup>The 539.90-minute use duration across all night and the 540-minute use duration across non-zero nights represented an individual adolescent of whom 50% of the participating nights were 539.90 or 540 minutes. During those nights, this adolescent had 8 to 88 app switches and used 5 to 16 unique apps, indicating active use of the smartphone throughout the whole night.
<sup>b</sup>Self-reported smartphone use behaviors and sleep were measured ever two weeks and measures based on within-participant median across their whole participation are reported.

Overnight, adolescents spent the most time on social media, followed by video watching, messaging, gaming, and communication (**Table 2**). The wide ranges of the medians of use metrics highlight the large variations between adolescents. For example, some adolescents used smartphones for 9 hours overnight while others did not use their smartphones at all for most nights. Further, ICCs for OSU metrics ranged from 0.09 to 0.58, indicating high to moderate levels of within-person variability.

To visualize both between-person and within-person variability in OSU, **Figure 1** shows boxplots of the overall use metrics across all nights (10PM–7AM) for each participant; **Figure E2** shows similar boxplots for these metrics during self-reported sleep time. Notably, even participants whose median and mean use duration was relatively low had occasional nights where the duration was very long.

**Figure 1.**
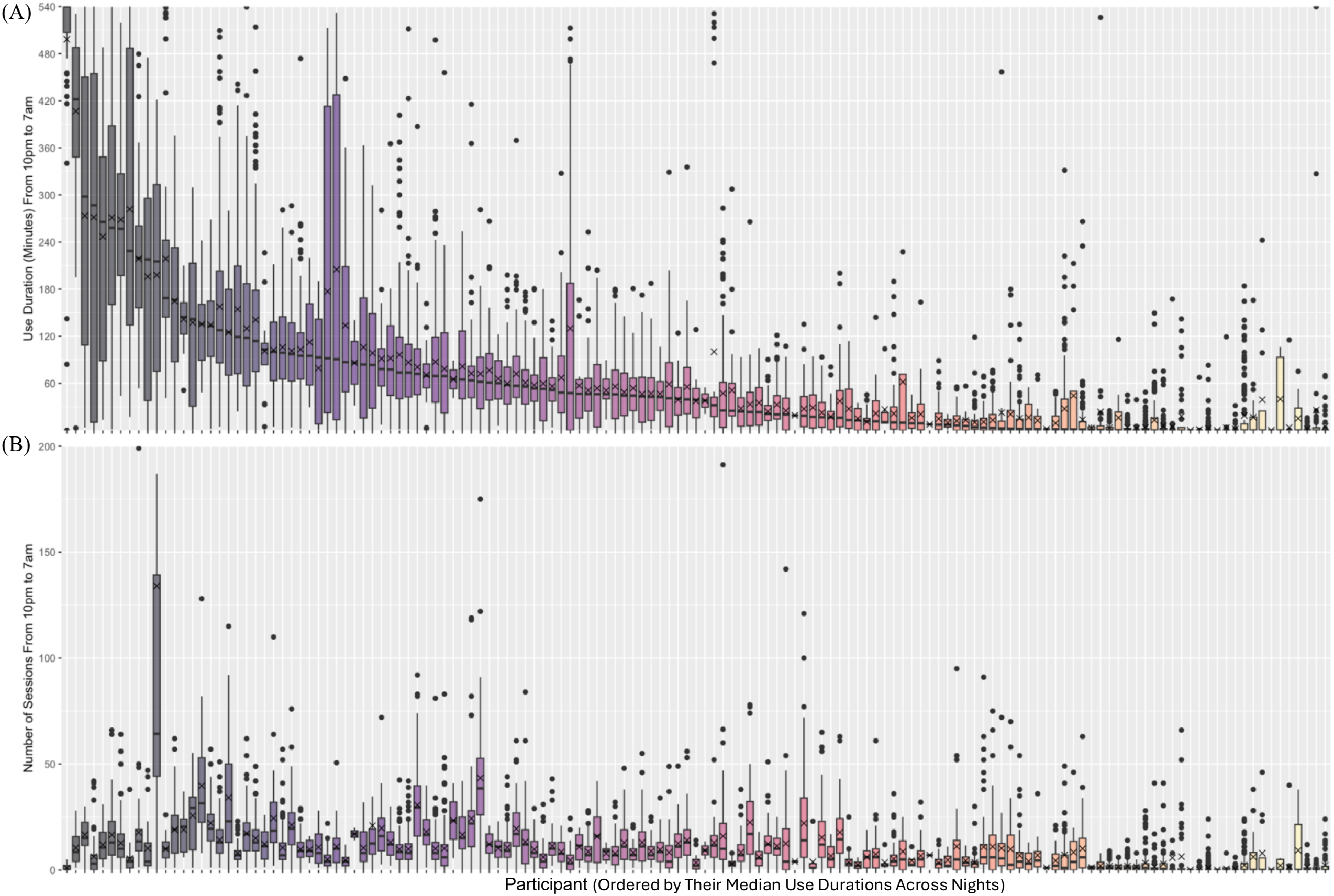
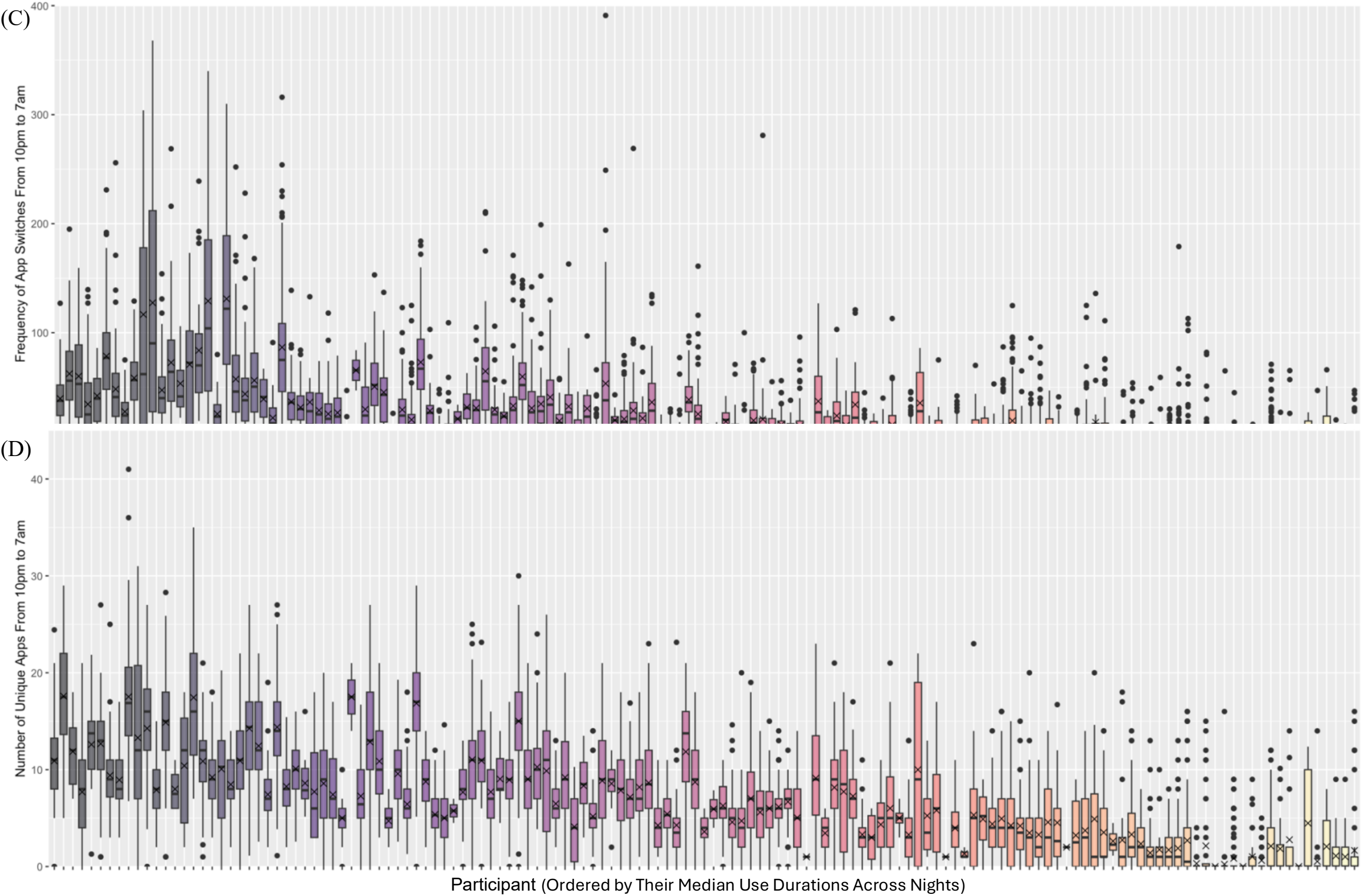
Boxplots for Overnight Smartphone (A) Use Duration, (B) Number of Sessions, (C) Frequency of App Switches, and (D) Number of Unique Apps, Across Nights Within Each Participant From 10PM to 7AM. Participants Ordered Left to Right by their Median Use Durations Across Nights. Note: Within each individual’s boxplot, the bolded horizontal line indicates the cross-night median, the cross sign indicates the cross-night mean, the bottom and upper edge indicates the 25^th^ and the 75^th^ percentile, respectively, the whiskers extend from the edges to the data points that are within 1.5 × Interquartile Range of the 25^th^ and the 75^th^ percentiles, and the dots represent all data points beyond the whiskers. Darker colors indicate higher cross-night median of OSU duration.

To further explore which apps contributed to the longest nights of OSU, we extracted all nights where use duration was over 3.32 hours (90th percentile). **Figure 2** shows distributions of participants’ top 10 apps (by cross-night averages) across these high-use nights. During these nights, YouTube was used the most. Social media apps including TikTok, Instagram, Discord, and Snapchat, and the video watching platform Netflix, also appeared among the most-used apps in some high-use nights. Google Chrome browser was used by the largest number of participants during these nights and Gmail was also frequently used. A fantasy puzzle game appeared as the 10th most used app, used by 2 adolescents across 39 high-use nights.

**Figure 2.**
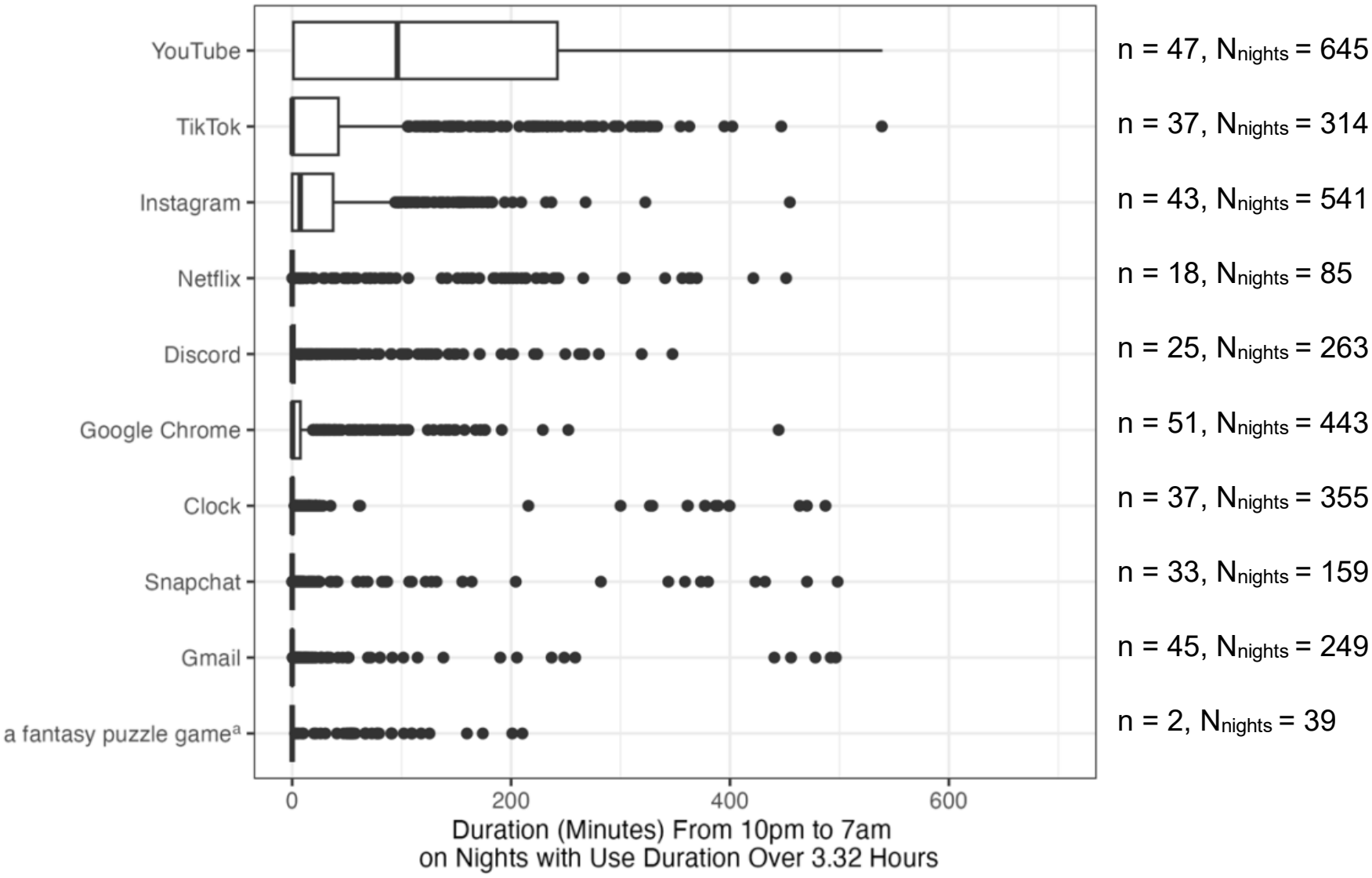
Boxplots for Use Duration (From 10PM to 7AM) of the Top 10 Most-Used Apps (by Mean duration) Across the Highest 10% of Smartphone Use Nights (Overall Use Duration > 90^th^ Percentile for the Entire Sample, Representing a Total of 820 Nights Across 64 Participants). Note: The Number of Participants (n) and Total Nights (N_nights_) of Use of Each App are Noted on the Right Side of the Figure. ^a^The actual name of the gaming app is not listed to help protect the privacy of participants.

When examining the top 10 apps used by each participant across the entire sample (total 296 apps; heatmap in **Figure E3**), we find commonalities (e.g., YouTube, TikTok, Instagram,

Discord, Google Chrome, Snapchat) used by many participants as well as many more unique apps used by only a small number of participants. Each participant had an idiosyncratic app use pattern, and no two participants displayed identical use patterns.

To identify factors associated with OSU, Bayesian MLM comparisons revealed that the hurdle lognormal model with the random slope of day of participation reached the best fit among candidate models. **Figure 3** and **Table E2** present associations with OSU for the hurdle component (odds ratio predicting use vs. no use, with 95% CI) and the non-zero use duration with the exponentiated coefficients and 95% CIs. There were no significant associations between OSU and temporal or demographic factors. Among self-reported behaviors, adolescents with higher frequencies of sleeping with the phone next to them on average had both higher likelihoods of smartphone use at night (2.26 [1.37–3.84]) and longer use durations (1.89 [1.45– 2.45]) than other adolescents. Also, adolescents had longer OSU during periods when they reported higher-than-usual frequency of sleeping with the phone next to them (1.05 [1.01–1.09]). Adolescents who reported later average bedtimes had greater OSU durations than other adolescents (1.56 [1.20–2.02]). Additional within-person associations revealed higher likelihood of OSU during periods when adolescents reported being woken at night by their phone more frequently (1.16 [1.05–1.28]) and earlier bedtimes (0.89 [0.80–0.99]) than usual. Also, they demonstrated longer OSU when feeling more addicted to their smartphone than usual (1.05 [1.01–1.09]) and reported later-than-usual bedtime (1.04 [1.00–1.08]) and shorter-than-usual sleep duration (0.96 [0.91–0.99]).

**Figure 3.**
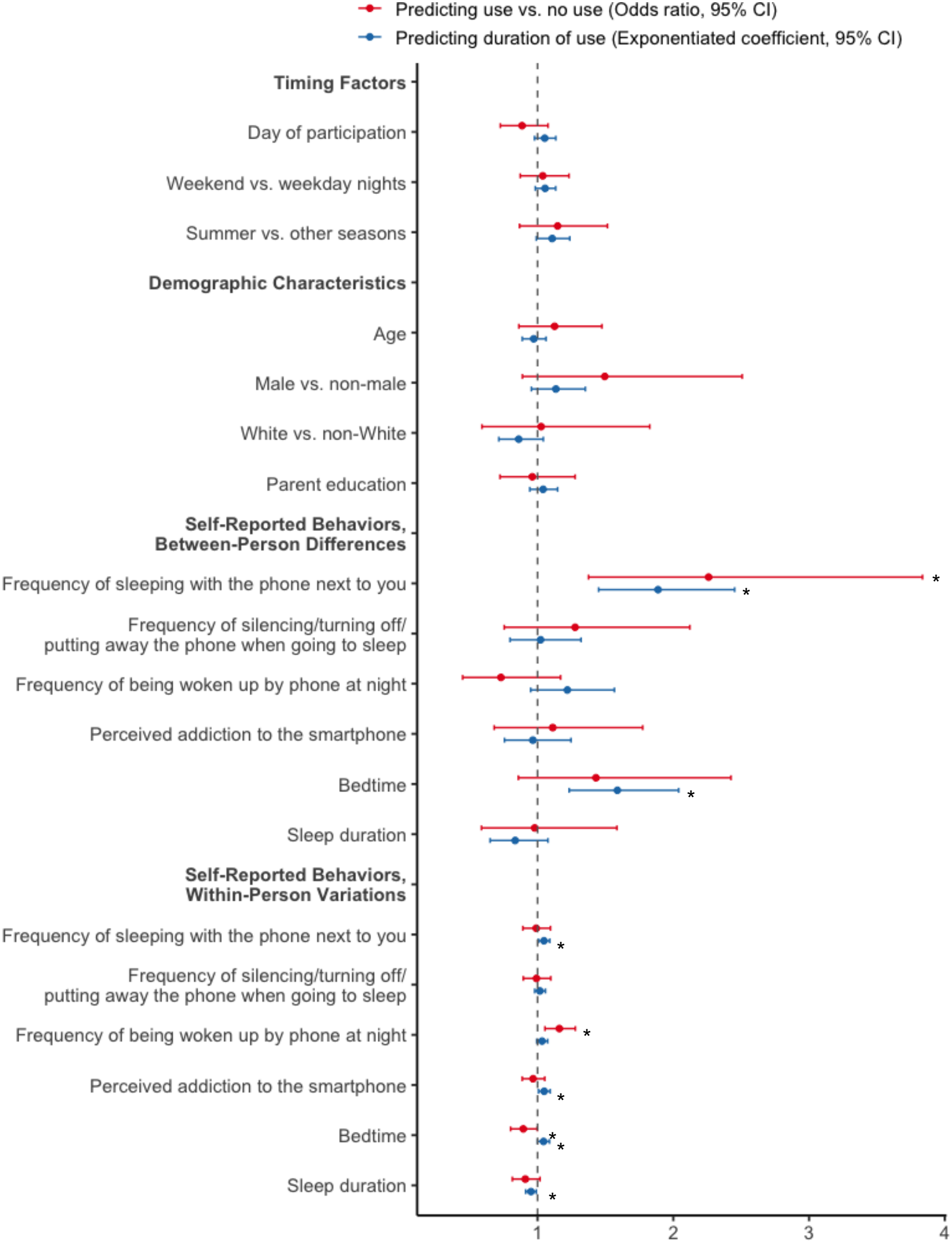
Forest Plots for Estimated Parameters from the Bayesian Multilevel Hurdle-Lognormal Models Examining Associations with Any Overnight Smartphone Use (Red) and Duration of Overnight Smartphone Use (Blue) During the 10PM to 7AM Period. Note: CI = Credible interval. * Indicates the 95% CI does not overlap with 1.

## Discussion

This prospective, longitudinal study of adolescents used continuous smartphone passive sensing and every two-week surveys to characterize objective OSU and its correlates.

Adolescents frequently used their smartphones overnight, with substantial between-person heterogeneity and within-person night-to-night variability. These findings provide an unprecedentedly comprehensive and detailed description of adolescent OSU, and highlight the importance of collecting longitudinal, objective data of smartphone use. We identified video watching and social media apps among the greatest contributors to the highest-use nights but also found tremendous idiosyncrasy in app use patterns overnight. We found that OSU did not vary by the day of the week or season of the year nor by age, parent education, gender or race and ethnicity among our sample of adolescents. As a potentially modifiable behavior, we identified sleeping with the smartphone nearby as associated with any OSU (between-person) and OSU duration (between- and within-person). Self-reported frequency of being woken up by the phone at night, perceived smartphone addiction, bedtime, and sleep duration were also correlates of OSU.

This study extends prior research on adolescent OSU in important ways. Most existing objective assessments of adolescent digital behavior have relied on relatively brief observation windows (e.g., 21 days) or school nights only [11,13,22]. By tracking participants’ smartphone use over 6 months, we were able to examine individual differences in OSU over longer periods and reveal meaningful within-person variability across time. The idiosyncratic patterns observed within individuals suggest that a single or brief assessment would not fully characterize any adolescent’s OSU behavior. From clinical and public health perspectives, this variability and idiosyncrasy suggest that interventions may need to address episodic variations (e.g., outlier nights) and periods of more consistent behavior beyond average levels of OSU for an adolescent. For example, adolescents who use smartphones excessively on some nights but not others may benefit from strategies that promote consistent device management routines at bedtime. Yet, the substantial between-person variability also highlights the importance of interventions targeted to high-risk individuals.

The passive sensing data allowed us to objectively identify specific apps used by adolescents overnight, which was impossible for prior research using self-reports. YouTube and social media apps, particularly including TikTok, Instagram, Discord, and Snapchat, accounted for the greatest share of overnight use by duration on the highest-use nights. These apps, with their engagement-driven algorithms, can be particularly difficult to disengage from once initiated, including during hours intended for sleep [23,24]. The concentration of these apps on high-use nights suggests that YouTube and social media may be key drivers of the most disruptive OSU occasions. These platforms warrant particular attention from researchers, clinicians, and policymakers concerned with adolescents’ sleep being disrupted and displaced by smartphone use.

Meanwhile not all overnight app use operates the same. YouTube and Netflix were among the most used apps during highest-use nights, but their use may reflect a qualitatively different pattern from the active social engagement characteristic of TikTok or Snapchat. Passive use, such as ambient audio or music left playing throughout the night, may not carry the same sleep-displacing effects. Consistent with this speculation, a study that tracked adolescents’ smartphone use for 3 weeks found that post-bedtime time spent on video players was not associated with sleep quality. Future work should investigate the content of different apps and distinguish between passive and active use.

Even the most commonly used apps were not universal across participants, and no two adolescents shared the same overnight app use profile. Across the full sample, 296 distinct apps appeared among each participant’s top 10 most-used overnight apps. This heterogeneity adds to the variability in OSU: adolescents differ not only in how much they use their phones overnight, but in the specific apps on which they spend time. Future research can benefit from person-specific analytic approaches capturing the individual-level diversity of app use.

Our 6-month longitudinal design also allowed us to examine modifiable, behavioral predictors of OSU both between-person and within-person. Our analysis revealed distinct patterns of factors associated with OSU likelihood and duration. Adolescents’ frequency of sleeping with the phone next to them was the strongest and most consistent predictor of higher OSU likelihood and of longer OSU duration. This finding aligns with research suggesting that device proximity is associated with higher likelihood of use [25]. Notably, the frequency of adolescents silencing or turning off the phone when they went to sleep was not associated with OSU likelihood or duration, though these have been commonly recommended as distraction-reduction strategies [26,27]. The modest negative correlation between this measure and adolescents’ sleeping with the phone next to them (**Table E3**) indicates that these behaviors co-occur to some degree but are not interchangeable. These patterns suggest that strategies such as silencing and turning off the phone at bedtime may be insufficient to constrain OSU; the more effective behavior appears to be physical separation, such as keeping the phone out of the bedroom. This points to a potential actionable target for parents, clinicians, and public health messaging.

Within-person associations also revealed that frequency of being woken up by the phone overnight predicted higher OSU likelihood on those nights. This result strengthens the abovementioned finding about the potential benefit of physical separation from the phone at night. In addition, self-reported bedtime showed a nuanced association with OSU: Later bedtime occasions were associated with reduced OSU likelihoods, but among adolescents and during nights when they did use their smartphones, later bedtime was associated with longer use. This pattern suggests that adolescents who go to bed late and still engage in OSU may represent a high-risk group.

## Limitations

This study has several limitations. First, despite the longitudinal design and large number of observations per participant, the sample size of 141 adolescents was relatively small given the demands and cost of intensive longitudinal data collection. Also, parents were disproportionately highly educated and all participants were Android users because of iOS restrictions. Thus, we cannot assume these findings will generalize to other samples and we may have had limited power to detect between-person associations in some measures. However, we did still detect between-person differences and associations between OSU and some behaviors. Replication in larger, more socioeconomically diverse samples is needed. Second, a lack of objectively measured sleep time precluded comparing OSU with actual sleep duration. We mainly used a pre-defined sleep window, 10PM–7AM, when adolescents are expected to sleep, based on national health recommendations. Third, although the behavioral correlates examined were measured every two weeks, an important strength compared to single or less-frequent measures, this interval may have been too long to capture variations in the nightly processes. Fourth, despite the data being collected fairly recently (2021–2022), the rapid development of digital technologies in recent years—including generative AI platforms—means that the current digital landscape might already be different for adolescents to some extent. More resources are needed for research on adolescents’ digital behaviors to support a paradigm shift with more rapid data collection, analysis, and publication of findings.

## Conclusions

In a prospective, longitudinal, 6-month study of objective smartphone use and surveys among 13–17-year-old adolescents, OSU was common between 10PM and 7AM, with substantial between-person heterogeneity and within-person variability. YouTube, social media apps (particularly TikTok, Instagram, Discord, and Snapchat), and Netflix accounted for the greatest share of OSU on highest-use nights. However, salient idiosyncrasy in app use was demonstrated across adolescents, highlighting the importance of person-centered analysis. Sleeping with the smartphone nearby was associated with any OSU and OSU duration. These findings point toward physical separation of phones from the sleep environment as a potential behavioral strategy to reduce OSU. Together, the findings provide a foundation for developing evidence-based guidance to adolescents, families, health professionals, and policymakers for reducing the interference of smartphones with adolescents’ sleep.

## Data Availability

All data produced in the present study are available upon reasonable request to the corresponding author.

## Acknowledgments

K. Farish Haydel (Stanford University) assisted with recruitment and data management. Sally M. McCarthy (Stanford University) assisted with IRB. Basel Hussein (University of Minnesota) assisted with data preprocessing. We are also grateful to the children and families who participated in the study.

## Funding Sources

This research was supported in part by the National Institute of Mental Health (R01MH138929; PI: Xiaoran Sun), the National Heart, Lung, and Blood Institute (R01HL169601; MPIs: Thomas N. Robinson, Nicholas Haber, Nilàm Ram, and Byron Reeves), the Stanford Maternal and Child Health Research Institute, the Department of Pediatrics at Stanford University, and the University of Minnesota Grant-in-Aid of Research, Artistry, and Scholarship program. The funding sources had no role in the design and conduct of the study; analysis and interpretation of the data; preparation, review, or approval of the manuscript; and decision to submit the manuscript for publication. The content is solely the responsibility of the authors and does not necessarily represent the official views of the National Institutes of Health.

## Acknowledgements of Support and Assistance

We are grateful to the youth and families who participated in the study. We also thank K. Farish Haydel for assisting with recruitment and data management, and Basel Hussein, for assisting with data preprocessing. These individuals were all compensated for their contributions.

## Conflict of Interest Disclosures

The authors have no conflicts of interest relevant to this article to disclose.

## List of Abbreviations

OSU: overnight smartphone use.
HIPAA: Health Insurance Portability and Accountability Act.
IRB: institutional review board.
CDC: Centers for Disease Control and Prevention.
ICC: intraclass correlation.
MLM: multilevel model(ing).
SD: standard deviation.
CI: credible interval.
IQR: interquartile range.

## Notes

### Competing Interest Statement

The authors have declared no competing interest.

### Author Declarations

IRB of Stanford University gave ethical approval for this work.

## References

1. Hale L, Hartstein LE, Zhou C. Screens and youth sleep. JAMA Pediatr. 2026;180(5):483-485. doi:10.1001/jamapediatrics.2026.0253

2. Lovato N, Gradisar M. A meta-analysis and model of the relationship between sleep and depression in adolescents: Recommendations for future research and clinical practice. Sleep Med Rev. 2014;18(6):521–529. doi:10.1016/j.smrv.2014.03.006

3. Telzer EH, Fuligni AJ, Lieberman MD, Galván A. The effects of poor quality sleep on brain function and risk taking in adolescence. Neuroimage. 2013;71:275–283. doi:10.1016/j.neuroimage.2013.01.025

4. Tu KM, Cai T. Reciprocal associations between adolescent peer relationships and sleep. Sleep Health. 2020;6(6):743–748. doi:10.1016/j.sleh.2020.01.019

5. Urrila AS, Artiges E, Massicotte J, et al. Sleep habits, academic performance, and the adolescent brain structure. Sci Rep. 2017;7:41678. doi:10.1038/srep41678

6. Stager LM, Thompson-Phillips K, Morgan CH, Watson CS, Grant M, Fobian AD. The impact of longitudinal patterns of adolescent sleep duration on adult C-reactive protein (CRP), waist-to-height ratio, and body mass index (BMI) among Black and White individuals. J Adolesc Health. 2023;73(4):776–783. doi:10.1016/j.jadohealth.2023.05.018

7. Brinberg M, Ram N, Yang X, et al. The idiosyncrasies of everyday digital lives: Using the Human Screenome Project to study user behavior on smartphones. Comput Human Beh. 2021;114:106570. doi:10.1016/j.chb.2020.106570

8. Molaib KM, Sun X, Ram N, Reeves B, Robinson TN. Agreement between self-reported and objectively measured smartphone use among adolescents and adults. Comput Hum Behav Rep. 2025;17:100569. doi:10.1016/j.chbr.2024.100569

9. Parry DA, Davidson BI, Sewall CJR, Fisher JT, Mieczkowski H, Quintana DS. A systematic review and meta-analysis of discrepancies between logged and self-reported digital media use. Nat Hum Behav. 2021;5(11):1535–1547. doi:10.1038/s41562-021-01117-5

10. Zhao Y, Hale L, Christakis DA. Evening phone use and sleep outcomes among youth. JAMA Pediatr. Published online October 19, 2026. doi:10.1001/jamapediatrics.2026.4902

11. Alexander JD, Nguyen-Louie TT, Gupta S, Cummins KM, Wade NE. Adolescent smartphone use, sleep, and physical activity: Daily associations between sensor-based measures in the adolescent brain cognitive development (ABCD) study. Psychiatry Res. 2025;349:116523. doi:10.1016/j.psychres.2025.116523

12. Bourke M, Maddren CI, Sippel F, Thomas G. Within-person association between daily screen use and sleep in youth: A systematic review and meta-analysis. JAMA Pediatr. 2026;180(5):500–509. doi:10.1001/jamapediatrics.2025.6490

13. Siebers T, Beyens I, Baumgartner SE, Valkenburg PM. Adolescents’ digital nightlife: The comparative effects of day- and nighttime smartphone use on sleep quality. Communic Res. 2026;53(5):632–658. doi:10.1177/00936502241276793

14. Brosnan B, Haszard JJ, Meredith-Jones KA, Wickham S, Galland BC, Taylor RW. Screen use at bedtime and sleep duration and quality among youths. JAMA Pediatr. 2024;178(11):1147–1154. doi:10.1001/jamapediatrics.2024.2914

15. Nagata JM, Singh G, Yang JH, et al. Bedtime screen use behaviors and sleep outcomes: Findings from the Adolescent Brain Cognitive Development (ABCD) Study. Sleep Health. 2023;9(4):497–502. doi:10.1016/j.sleh.2023.02.005

16. Reeves B, Robinson T, Ram N. Time for the Human Screenome Project. Nature. 2020;577(7790):314–317. doi:10.1038/d41586-020-00032-5

17. Sohn SY, Krasnoff L, Rees P, Kalk NJ, Carter B. The association between smartphone addiction and Sleep: A UK cross-sectional study of young adults. Front Psychiatry. 2021;12:629407. doi:10.3389/fpsyt.2021.629407

18. Sun X, Molaib K, Xu T, et al. Objectively measured social media use and weight concerns and dieting in adolescents. JAMA Pediatr. 2026;180(2):212–214. doi:10.1001/jamapediatrics.2025.4744

19. Paruthi S, Brooks LJ, D’Ambrosio C, et al. Consensus statement of the American Academy of Sleep Medicine on the recommended amount of sleep for healthy children: Methodology and discussion. J Clin Sleep Med. 2016;12:1549–1561. doi: 10.5664/jcsm.6288

20. Kruschke JK. Bayesian Analysis Reporting Guidelines. Nat Hum Behav. 2021;5:1282– 1291. doi:10.1038/s41562-021-01177-7

21. Zhang Z, Hamagami F, Wang L, Nesselroade JR, Grimm KJ. Bayesian analysis of longitudinal data using growth curve models. Int J Behav Dev. 2007;31(4):374–383. doi:10.1177/0165025407077764

22. Nagata JM, Kim KE, Leong AW, Christakis DA, Baker FC, Hale L. Smartphone use on school nights in the Adolescent Brain Cognitive Development Study. JAMA Pediatr. 2026;180(8):908–911. doi:10.1001/jamapediatrics.2026.1707

23. Ciudad-Fernández V, Zarco-Alpuente A, Escrivá-Martínez T, Herrero R, Baños R. How adolescents lose control over social networks: A process-based approach to problematic social network use. Addict Behav. 2024;154;1008003. doi:10.1016/j.addbeh.2024.108003

24. Conte G, Iorio GD, Esposito D et al. Scrolling through adolescence: A systematic review of the impact of TikTok on adolescent mental health. Eur Child Adolesc Psychiatry. 2025;34;1511–1527. doi:10.1007/s00787-024-02581-w

25. Heitmayer M. When the phone’s away, people use their computer to play: Distance to the smartphone reduces device usage but not overall distraction and task fragmentation during work. Front Comput Sci. 2025;7;1422244. doi:10.3389/fcomp.2025.1422244

26. About Sleep. U.S. Centers for Disease Control and Prevention. May 15, 2024. Accessed June 29, 2026. https://www.cdc.gov/sleep/about/index.html

27. How to sleep better infographic. American Heart Association. Accessed June 29, 2026. https://www.heart.org/en/healthy-living/healthy-lifestyle/sleep/how-to-sleep-better-infographic

