## appendices for "Objectively Measured Overnight Smartphone Use Among Adolescents: Who, What, When, and How?"


**Appendix A.** Details of Reducing Overnight Smartphone Use Overestimation Informed by Screenshot Data

**Appendix B.** Details of Measures for Potential Correlates of Overnight Smartphone Use

**Appendix C.** Details of Bayesian Multilevel Modeling: Model Comparisons and Estimations

**Appendix D.** Details of Missing Data Handling

**Appendix E.** Supplemental Tables (Tables E1-E3) and Figures (Figures E1-E3)

**Table E1.** Objective Overnight Smartphone Use Metrics (Nightly) Between Self-Reported Bedtime and Wake-up Time for the Total Sample, Based on Cross-Night Median Within Each Participant Across All Nights and Across Nights Where the Smartphone was Used (i.e., Non-Zero Use Nights), and Cross-Night Intraclass Correlation Coefficients (ICC).

**Table E2**. Bayesian Multilevel Hurdle-Lognormal Model Examining Associations with Any Overnight Smartphone Use and Overnight Smartphone Use Duration From 10pm to 7am

**Table E3**. Correlations Across Self-Reported Smartphone Use Behaviors and Sleep Variables

**Figure E1.** Boxplots for Overnight Smartphone Use Duration, Number of Sessions, Frequency of App Switches, and Number of Unique Apps During Each Hour Between 10PM and 7AM, Based on the Median Across Nights During Each Hour Within Each Participant

**Figure E2.** Boxplots for Overnight Smartphone Use Duration (a), Number of Sessions (b), Frequency of App Switches (c), and Number of Unique Apps (d), Across Nights Within

Each Participant Between the Self-Reported Bedtime and Wake-up Time. Participants Ordered Left to Right by their Median Use Durations Across Nights.

**Figure E3.** Heatmap of Top 10 Apps Used by Each Participant From 10pm to 7am, Ordered Top to Bottom by Mean Duration of Use Across the Entire Sample

**Appendix A.** Details of Reducing Overnight Smartphone Use Overestimation Informed by Screenshot Data

Before computing the OSU metrics, given existing studies that excluded system apps, screen displays, and alarm clock apps for analysis,[1] we examined screenshots collected by the Screenomics app during continuous use sessions of system apps (e.g., Android launcher apps, device maintenance), screensavers (e.g., Dreams, Google Photos), and clock apps during the overnight period. Among these apps, we identified specific apps with sessions consisting only of consecutive lock screens, home screens, or timers without any other app content, as shown in the screenshots. The distribution of continuous sessions for these apps (53,839 total sessions) during the overnight period was highly skewed, with 75% under 10 seconds and the maximum exceeding 9 hours. Unlike prior research that removed all such sessions, we only excluded sessions above the 99th percentile (435 seconds), reasoning that relatively short use of these apps could represent active engagement (e.g., checking time on the lock screen), while longer sessions likely represented instances when participants accidentally left the screen activated. This step, based on systematic screenshot review, should reduce the likelihood of overestimating adolescents’ OSU.

---

1. Alexander JD, Nguyen-Louie TT, Gupta S, Cummins KM, Wade NE. Adolescent smartphone use, sleep, and physical activity: Daily associations between sensor-based measures in the adolescent brain cognitive development (ABCD) study. *Psychiatry Res*. 2025;349:116523. doi:10.1016/j.psychres.2025.116523

**Appendix B.** Details of Measures for Potential Correlates of Overnight Smartphone Use

Predictors indicating timing of each night include the following three variables. Day of participation was coded as the number of days into participation for each participant and each night. Weekend v. weekday night: 1 = Friday and Saturday nights; and 0 = Sunday to Thursday nights. Season: 1 = summer months (June, July, and August) and 0 = other months.

Demographic characteristics were computed or coded based on participants’ self-reports at baseline. Age was computed as the time lapse between the self-reported date of birth and the baseline survey completion date. Gender: 1 = male; and 0 = female or other. Child race and ethnicity: 1 = White; and 0 = non-White. Parent highest education level: 8 = 8th grade or less; 10 = some high school without graduation; 12 = high school graduate or GED; 14 = some college or technical college; 15 = associate’s degree;16 = bachelor’s degree; and 18 = master’s, professional, or doctoral degree.

Self-reported smartphone behaviors were assessed every two weeks through online surveys. Adolescents responded to the question “How often do you sleep with your phone next to you?” on a 5-point scale (0 = never, 1 = hardly ever, 2 = some nights, 3 = most nights, 4 = every nights). They responded to the question “How often, if ever, do you silence, put away, or turn off your phone when going to sleep?” on a 5-point scale (0 = never, 1 = hardly ever, 2 = some of the time, 3 = most of the time, 4 = all of the time). They responded to the question “How often, if ever, are you woken up by your phone during the night (such as by a call, text, or notification)?” on a 5-point scale (0 = never, 1 = hardly ever, 2 = some nights, 3 = most nights, 4 = every nights). They responded “Yes” (coded as 1) or “No” (coded as 0) to the question “Would you describe yourself as ‘addicted’ to your phone?”

Bedtime and wake-up time were assessed every two weeks through online surveys. Adolescents responded to the questions “During the past two weeks, what time (Hour, Minute, AM/PM) have you usually gone to bed on school/non-school nights?” and “During the past two weeks, what time (Hour, Minute, AM/PM) have you usually gotten up in the morning on school/non-school days?” We matched their bedtime reported on school nights with nights on Sunday through Thursday, and their bedtime reported on non-school nights with Friday and Saturday nights. We matched their wakeup time reported on school days with Monday to Friday mornings (i.e., nights of Sunday through Thursday) and the wakeup time reported on non-school days with Saturday and Sunday mornings (i.e., nights of Friday and Saturday). For analysis, bedtime was coded as the difference in hours between the self-reported bedtime and noon. Sleep duration was computed as the number of minutes between the bedtime and wakeup time each night.

All the continuous variables (day of participation, age, parent education level, and within-person and between-person components of the self-reported smartphone and sleep behaviors) were scaled by mean and standard deviation before Bayesian multilevel modeling imputation and analysis.

**Appendix C.** Details of Bayesian Multilevel Modeling: Model Comparisons and Estimations

To select the optimal model between the hurdle lognormal and hurdle gamma models, we fit unconditional two-level models (nights clustered within participants) where use duration was the outcome and the day of participation was the only predictor, and compared predictive accuracy between the two models using the leave-one-out (LOO) cross-validation method.[2] We used the same method to decide within each model, whether including the random slope of the day of participation led to a better accuracy. Upon identifying the best-fitting model, we then estimated the Bayesian multilevel model by adding all potential predictors of overnight smartphone use (OSU) and results revealed how each predictor relates to the likelihood of overnight use (vs. no use) and to its duration when use occurred.

Estimation was based on four Markov chain Monte Carlo (MCMC) chains of 3,000 iterations each, including 1,500 warm-up iterations, yielding 6,000 post-warm-up samples from the posterior distributions. Weakly informative priors were specified. Regression coefficients were assigned Normal(0, 1) priors. The intercept of the positive (lognormal) component was assigned a Student’s $t$ prior with 3 degrees of freedom (location = median of OSU duration consistent with lognormal or gamma distributions, scale = 10), reflecting the expected range of overnight smartphone use duration. Standard deviations of the random effects and the residual standard deviation were assigned Student’s $t(3, 0, 2)$ priors. The hurdle (zero) component intercept was assigned a Student’s $t(3, 0, 2)$ prior. Correlations among random effects were assigned the default LKJ(1) prior implemented in brms. Missing values in both the outcome and predictor variables were handled within the Bayesian estimation using the mi() functionality in

---

2. Vehtari A, Gelman A, Gabry J. Practical Bayesian model evaluation using leave-one-out cross-validation and WAIC. *Stat Comput.* 2017;27(5):1413-1432. doi: 10.1007/s11222-016-9696-4

the ‘brms’ package, whereby missing values were jointly estimated with the substantive multilevel model under the Missing at Random assumption. Convergence of the MCMC chains was assessed by inspection of trace plots, posterior distributions, R-hat statistics, effective sample sizes, and posterior predictive checks. All reported models showed satisfactory convergence (all R-hat values ≈ 1.00 and adequate effective sample sizes). Statistical evidence was evaluated using posterior estimates and their 95% credible intervals. Regression coefficients from the positive component were exponentiated and interpreted as multiplicative effects on the expected duration of OSU conditional on use, whereas coefficients from the hurdle component were exponentiated and interpreted as odds ratios for having no smartphone use overnight. Exponentiated coefficients whose 95% credible intervals excluded 1 were interpreted as showing evidence of an association.

#### **Appendix D.** Details of Missing Data Handling

We used a simulation-validated, multi-step, single imputation approach to accommodate missing data due to the Screenomics app occasionally being disabled by the device operating system, stopped or uninstalled by a participant, or paused to preserve smartphone memory or battery.[3] Specifically, simulations based on complete data revealed that to provide valid single imputation for the overnight smartphone use (OSU) indices of each night, at least 25 minutes of non-missing data were needed for each hour, and at least 6 such hours were needed for each night. Thus, we retained data from all nights meeting these criteria and conducted single imputations based on the proportion of each OSU metric to the non-missing data duration. We treated nights that did not meet these criteria as missing. In the Bayesian multilevel modeling analysis, missing data for these nights, as well as missingness for the predictors, was handled using the mi() functionality in the ‘brms’ package (eMethods3).

---

3. Sun X, Molaib K, Xu T, et al. Objectively Measured Social Media Use and Weight Concerns and Dieting in Adolescents. *JAMA Pediatr.* 2026;180(2):212–214. doi:10.1001/jamapediatrics.2025.4744

### **Appendix E.** Supplemental Tables (Tables E1-E3) and Figures (Figures E1-E3)

**Table E1.** Objective Overnight Smartphone Use Metrics (Nightly) Between Self-Reported Bedtime and Wake-up Time for the Total Sample, Based on Cross-Night Median Within Each Participant Across All Nights and Across Nights Where the Smartphone was Used (i.e., Non-Zero Use Nights), and Cross-Night Intraclass Correlation Coefficients (ICC).

| Variable | Median (IQR) | Range | Mean (SD) | ICC[a] |
| --- | --- | --- | --- | --- |
| **Use duration (minutes)** | | | | |
| All nights | 14.26 (1.05—50.51) | 0—480.00 | 37.14 (64.79) | 0.51 |
| Non-zero use nights | 22.37 (8.12—58.28) | 0.17—480.00 | 46.69 (67.56) | - |
| **Number of sessions** | | | | |
| All nights | 3.00 (1.00—7.00) | 0—31.28 | 4.99 (5.65) | 0.17 |
| Non-zero use nights | 5.00 (2.71—8.50) | 0—38.00 | 6.66 (6.24) | - |
| **Frequency of app switches** | | | | |
| All nights | 6.50 (1.00—16.50) | 0—76.95 | 11.63 (14.65) | 0.35 |
| Non-zero use nights | 10.00 (4.71—19.00) | 0—76.95 | 15.04 (15.60) | - |
| **Number of unique apps** | | | | |
| All nights | 4.00 (2.00—7.00) | 0—14.67 | 4.66 (3.69) | 0.35 |
| Non-zero use nights | 5.00 (3.00—8.00) | 1.00—16.33 | 5.93 (3.36) | - |
| **Social apps duration (minutes)** | | | | |
| All nights | 0 (0—7.20) | 0—71.75 | 7.44 (14.91) | 0.27 |
| Non-zero use nights | 6.66 (0—24.07) | 0—244.99 | 18.71 (30.58) | - |
| **Video Watching apps duration (minutes)** | | | | |
| All nights | 0 (0—0) | 0—400.04 | 10.90 (44.49) | 0.57 |
| Non-zero use nights | 0 (0—6.93) | 0—322.34 | 15.70 (45.82) | - |
| **Communication apps duration (minutes)** | | | | |
| All nights | 0 (0—0.16) | 0—7.88 | 0.48 (1.23) | 0.09 |
| Non-zero use nights | 0.03 (0—0.58) | 0—9.25 | 0.75 (1.60) | - |
| **Messaging apps duration (minutes)** | | | | |
| All nights | 0 (0—0.25) | 0—57.22 | 0.90 (5.13) | 0.29 |
| Non-zero use nights | 0 (0—0.79) | 0—60.04 | 1.28 (5.66) | - |
| **Gaming apps duration (minutes)** | | | | |
| All nights | 0 (0—0) | 0—24.30 | 0.44 (2.87) | 0.17 |
| Non-zero use nights | 0 (0—0) | 0—24.30 | 0.64 (3.08) | - |

Abbreviations: IQR, interquartile range; SD, standard deviation.

[a]ICC, intraclass correlation coefficient, indicating the proportion of variance attributable to stable between-person differences. Unlike other measures shown in the table, ICCs were calculated across all nights across all participants instead of being computed based on the cross-night, within-participant median.

**Table E2.** Bayesian Multilevel Hurdle-Lognormal Model Examining Associations with Any Overnight Smartphone Use and Overnight Smartphone Use Duration From 10pm to 7am

| **Predictors** | **Associations with use vs. no use (Odds Ratio, 95% CI)** | **Associations with duration of use (Exponentiated coefficient, 95% CI)** |
| --- | --- | --- |
| Intercept | **13.12 (7.08—24.62)** | **0.42 (0.54—0.32)** |
| **Timing Factors** | | |
| Day of participation | 0.88 (0.72—1.08) | 1.05 (0.98—1.13) |
| Weekend vs. weekday nights | 1.04 (0.87—1.23) | 1.05 (0.98—1.13) |
| Summer vs. other seasons | 1.15 (0.87—1.51) | 1.11 (0.99—1.24) |
| **Demographic Characteristics** | | |
| Age | 1.12 (0.86—1.47) | 0.97 (0.89—1.06) |
| Parent education | 0.96 (0.72—1.28) | 1.04 (0.94—1.15) |
| Male vs. non-male | 1.49 (0.89—2.51) | 1.13 (0.95—1.35) |
| White vs. non-White | 1.03 (0.59—1.83) | 0.86 (0.71—1.04) |
| **Self-Reported Behaviors, Between-Person Differences** | | |
| Frequency of sleeping with the phone next to you | **2.26 (1.37—3.84)** | **1.89 (1.45—2.45)** |
| Frequency of silencing/turning off/putting away the phone when going to sleep | 1.28 (0.75—2.12) | 1.02 (0.80—1.32) |
| Frequency of being woken up by phone at night | 0.73 (0.45—1.17) | 1.22 (0.95—1.57) |
| Perceived addiction to the smartphone | 1.11 (0.68—1.77) | 0.96 (0.75—1.25) |
| Bedtime | 1.43 (0.86—2.42) | **1.56 (1.20—2.02)** |
| Sleep duration | 0.98 (0.59—1.58) | 0.83 (0.65—1.08) |
| **Self-Reported Behaviors, Within-Person Variations** | | |
| Frequency of sleeping with the phone next to you | 0.99 (0.89—1.09) | **1.05 (1.01—1.09)** |
| Frequency of silencing/turning off/putting away the phone when going to sleep | 0.99 (0.89—1.10) | 1.02 (0.98—1.06) |
| Frequency of being woken up by phone at night | **1.16 (1.05—1.28)** | 1.03 (0.99—1.07) |
| Perceived addiction to the smartphone | 0.97 (0.89—1.05) | **1.05 (1.01—1.09)** |
| Bedtime | **0.89 (0.80—0.99)** | **1.04 (1.00—1.08)** |
| Sleep duration | 0.91 (0.81—1.02) | **0.96 (0.91—0.99)** |
| **Random Effects (Estimate, 95% CI)** | | |
| SD (Intercept) | 2.35 (1.96—2.83) | 1.22 (1.07—1.40) |
| SD (Slope—day of participation) | 0.61 (0.44—0.80) | 0.31 (0.24—0.39) |
| Cor (Intercept, slope) | -0.09 (-0.45—0.29) | 0.12 (-0.13—0.37) |

Note: Non-zero versus zero represents comparisons between overnight smartphone use and no overnight smartphone use. Non-zero duration represents the duration of overnight smartphone use on nights with overnight smartphone use. All continuous variables were standardized for the ease of Bayesian estimation (for the self-reported behaviors, between-person and within-person variables were standardized separately). When the 95% credible interval (CI) for the odds ratio or the exponentiated coefficient does not include 1 (bolded in the table), there is strong evidence that the predictor has a non-zero association with the outcome.

**Table E3.** Correlations Across Self-Reported Smartphone Use Behaviors and Sleep Variables

| Variable | 1 | 2 | 3 | 4 | 5 | 6 |
| --- | --- | --- | --- | --- | --- | --- |
| 1. Frequency of sleeping with the phone next to you | — | -0.42*** | 0.10 | 0.35*** | 0.36*** | 0.02 |
| 2. Frequency of silencing/turning off/<br>putting away the phone when going to sleep | -0.38*** | — | -0.23** | -0.22* | -0.23** | -0.14 |
| 3. Frequency of being woken up by phone at night | 0.07* | -0.15*** | — | 0.14 | -0.01 | 0.36*** |
| 4. Perceived addiction to the smartphone | 0.28*** | -0.20*** | 0.04 | — | 0.12 | -0.01 |
| 5. Bedtime | 0.30*** | -0.28*** | -0.03 | 0.09** | — | -0.36*** |
| 6. Sleep duration | -0.03 | 0.04 | 0.17*** | -0.11*** | -0.32*** | — |

*Note*. Correlations among two-week periods are below the diagonal, and between-person correlations are above the diagonal.
*$p<.05$, **$p<.01$, ***$p<.001$

**Figure 1.** Boxplots for Overnight Smartphone Use Duration, Number of Sessions, Frequency of App Switches, and Number of Unique Apps During Each Hour Between 10PM and 7AM, Based on the Median Across Nights During Each Hour Within Each Participant

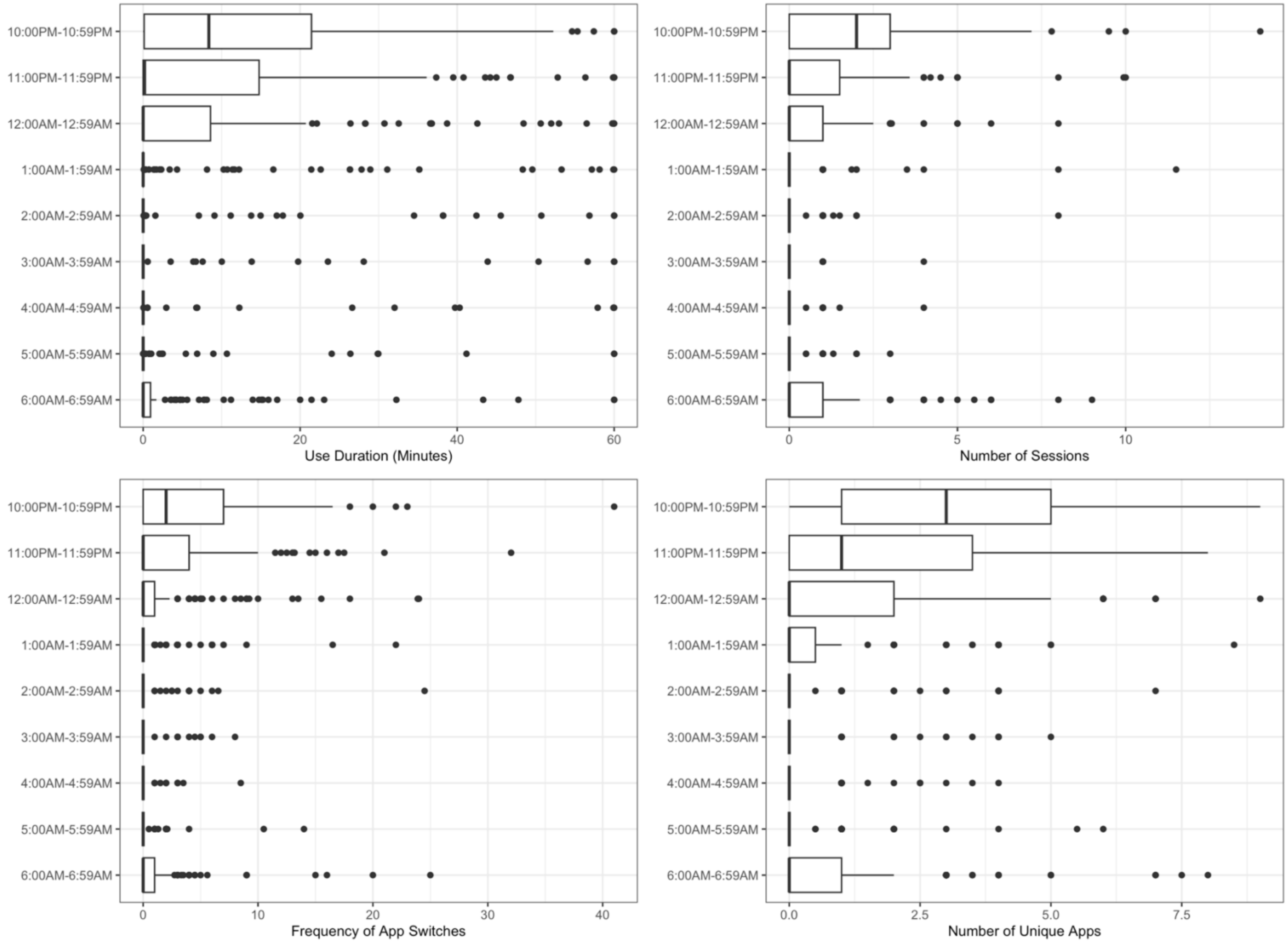

**Figure E2.** Boxplots for Overnight Smartphone (A) Use Duration, (B) Number of Sessions, (C) Frequency of App Switches, and (D) Number of Unique Apps, Across Nights Within Each Participant Between the Self-Reported Bedtime and Wake-up Time. Participants Ordered Left to Right by their Median Use Durations Across Nights.

(A)

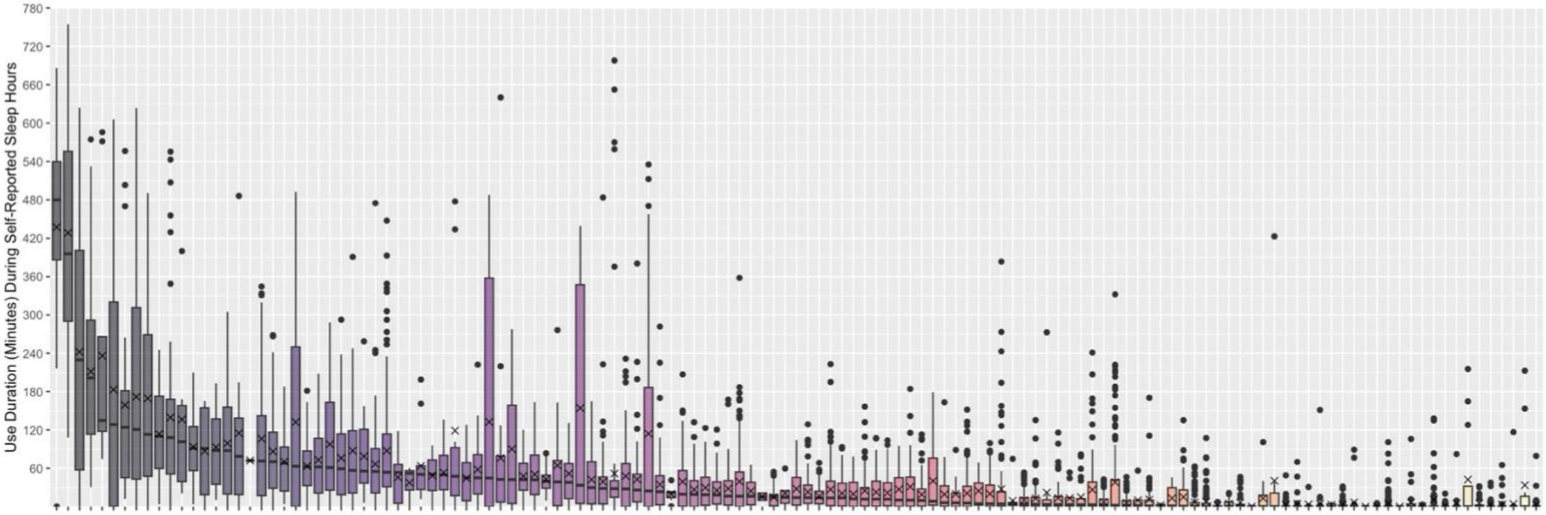



(B)

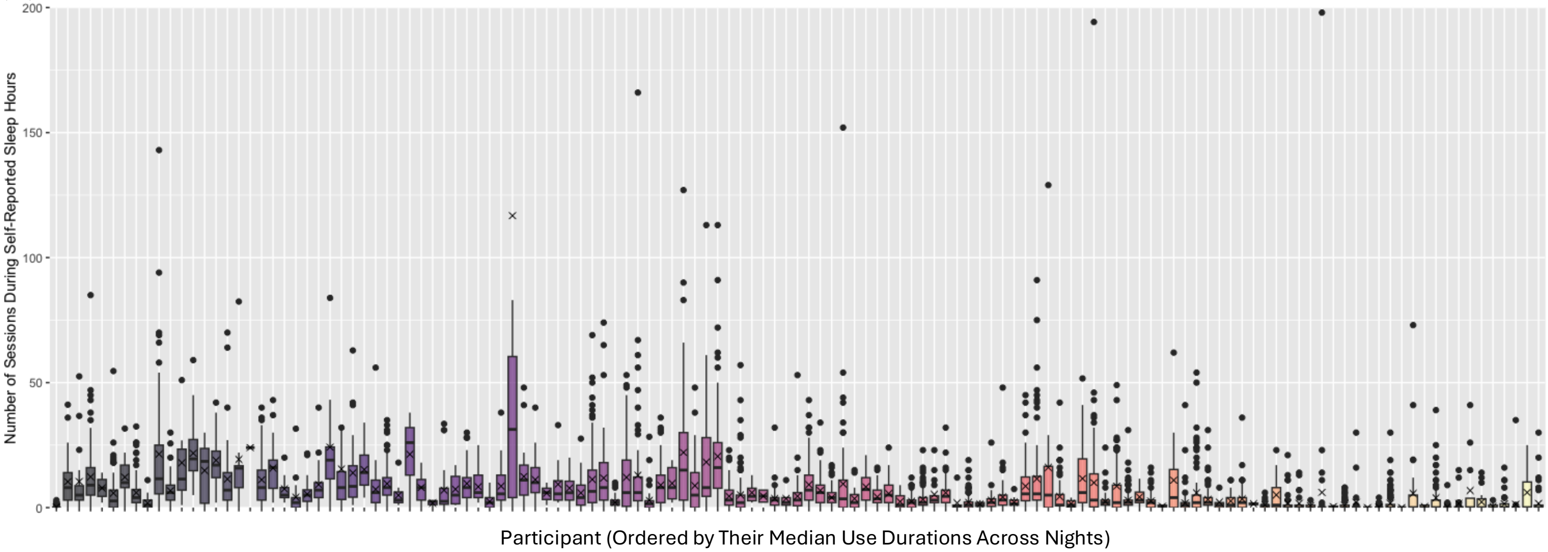



(b)

(C)

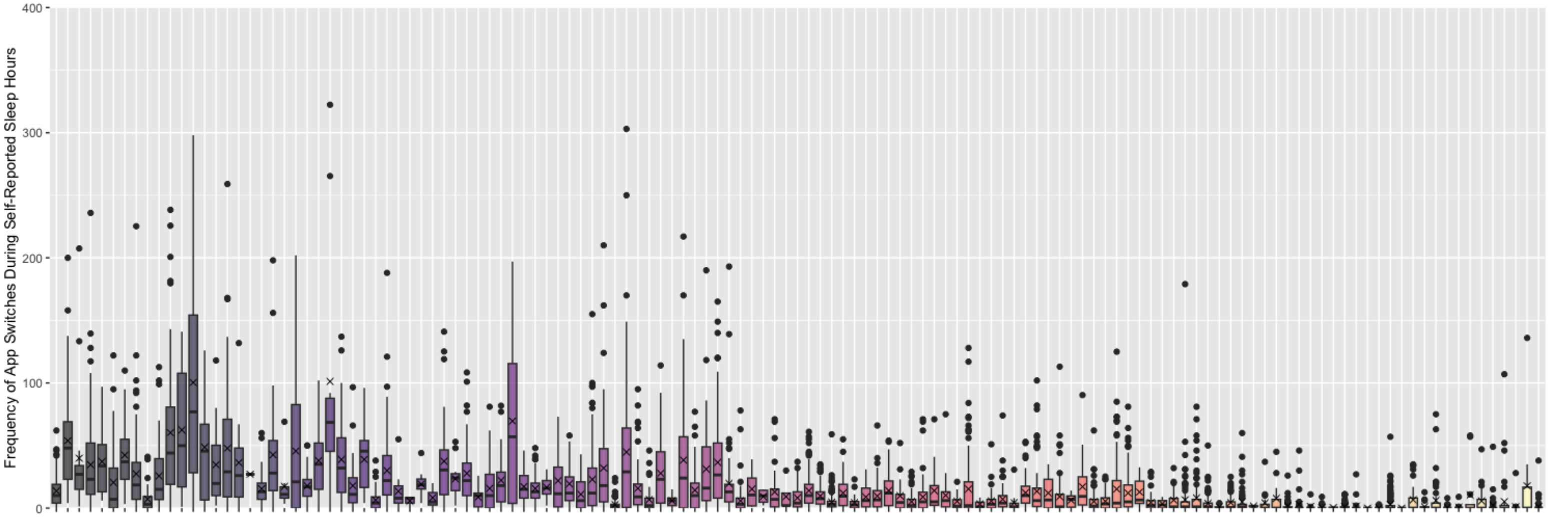


(D)

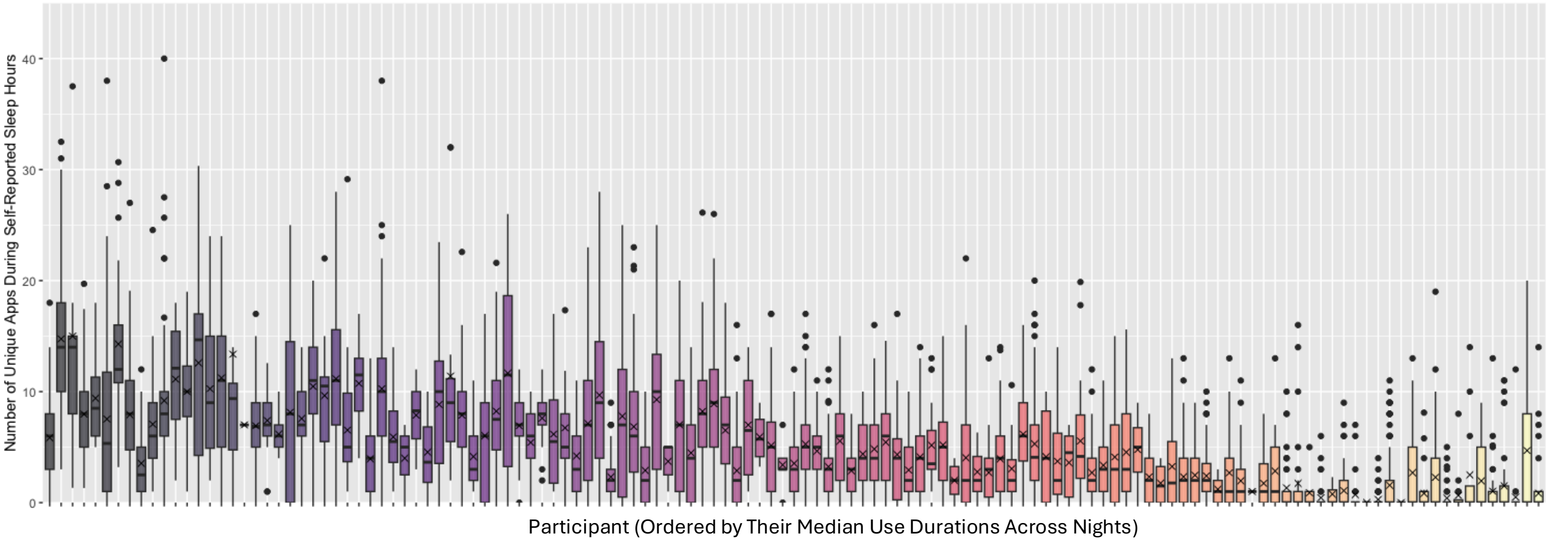


(d)

Note: Within each individual’s boxplot, the bolded horizontal line indicates the cross-night median, the cross sign indicates the cross-night mean, the bottom and upper edge indicates the $25^{th}$ and the $75^{th}$ percentile, respectively, the whiskers extend from the edges to the data points that are within 1.5 × Interquartile Range of the $25^{th}$ and the $75^{th}$ percentiles, and the dots represent all data points beyond the whiskers. Darker colors indicate higher cross-night median of OSU duration.

**Figure E3.** Heatmap of Top 10 Apps Used by Each Participant From 10pm to 7am, Ordered Top to Bottom by Mean Duration of Use Across the Entire Sample

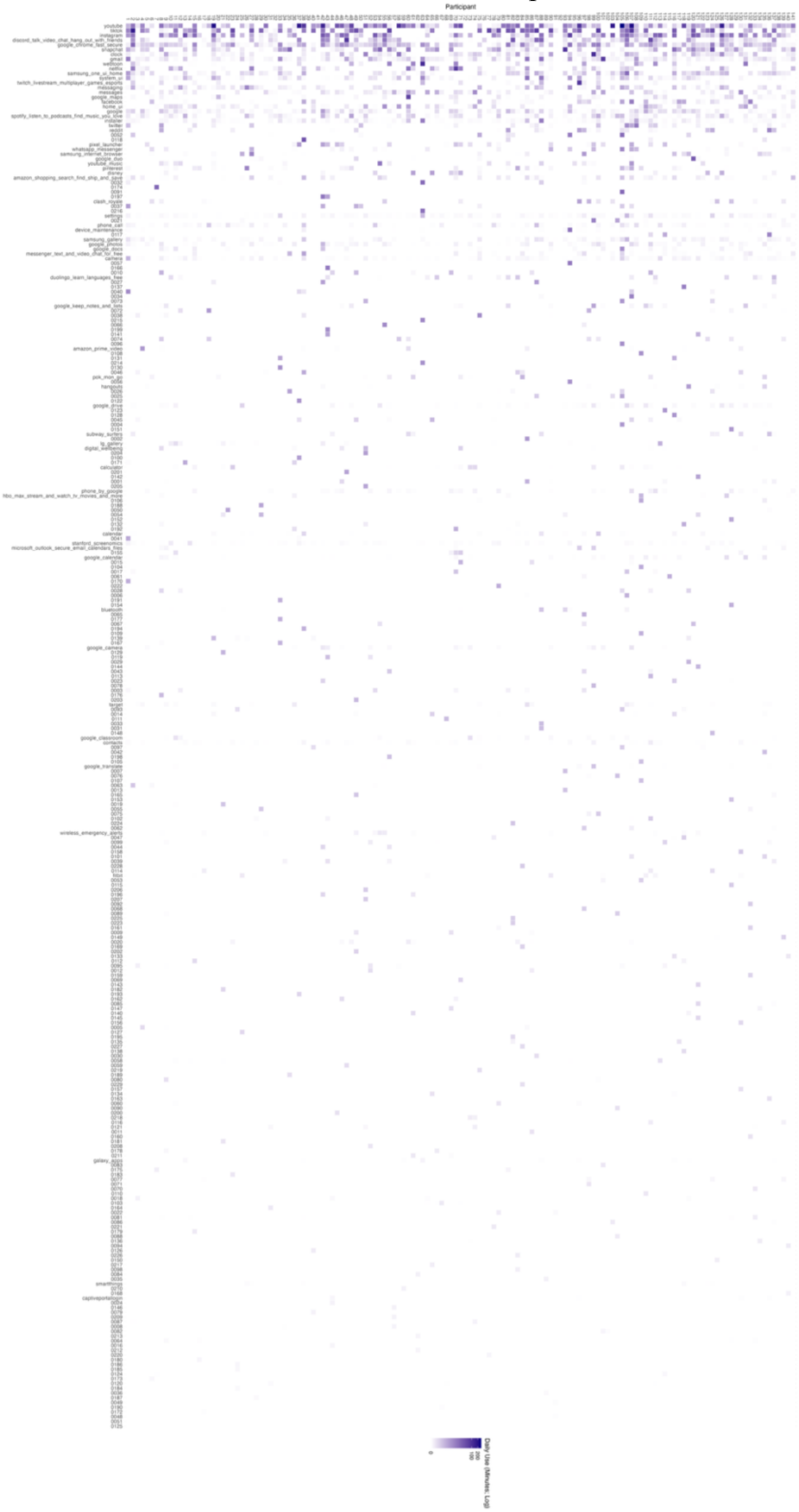


Note: To obscure participant identities, apps are listed by a four-digit number rather than its app name if included among the top 10 by less than 10 different participants.
